# Heat, Sleep, and Depressive Symptoms Among Pregnant and Postpartum Women in Northern Senegal

**DOI:** 10.64898/2026.12.14.26370470

**Authors:** Jean-Marc Goudet, Mouhammad Zaidou, Andrainolo Ravalihasy, Rémi Lefèvre, Fatimata Sow, Jihye Park, Emmanuel Bonnet, Adama Faye, Joshua Wortzel, Valéry Ridde

**Author notes:** Current affiliation of Jihye Park: independent researcher. Corresponding author: Jean-Marc Goudet, Centre Population et Développement (Ceped UMR 196), Inserm U1348, Université Paris Cité, IRD, 45 rue des Saints-Pères, 75006 Paris, France.

## Abstract

**Background:** Extreme heat is becoming more frequent, but its day-to-day effects on perinatal mental health in Sahelian, low-resource settings remain unclear. We examined associations of previous-day maximum temperature with daily depressive and anxiety symptoms in pregnant and postpartum women, and mediation by sleep.

**Methods:** We followed women in 4 sites of the Matam region, northern Senegal, with up to 21 interviewer-administered daily assessments (June–July 2026). Outcomes were depressive symptoms (adapted PHQ-2; 0-6), anxiety (adapted GAD-2; 0-8), irritability, mood, and sleep quality (0-4). Linear mixed models separated within-woman from between-woman associations, modeling time in the study with early-assessment indicators and a linear trend (primary model) or as categorical rank (sensitivity model).

**Results:** The 223 women (68 pregnant) contributed 4681 assessments. In the primary model, each 5 °C higher previous-day maximum temperature (Tmax) was associated with higher depressive symptom scores (β, 0.25; 95% CI, 0.09-0.41) and poorer sleep quality (β, 0.35; 95% CI, 0.21-0.50), but not with anxiety; in the sensitivity model, no estimate remained significant after Holm correction. The association with poor sleep quality was stronger on indoor-only nights (difference, 0.23; 95% CI, 0.09-0.37). Within women, a 1-point worse-than-mean sleep quality score was associated with higher depressive symptom scores (β, 0.40; 95% CI, 0.36-0.45). The exploratory indirect association through sleep quality was 0.14 (95% CI, 0.07-0.24) in the primary model only.

**Conclusions:** Hotter days were associated with worse sleep, especially indoors, and modestly with higher next-day depressive symptoms. Sleep and nighttime thermal conditions warrant study as intervention targets.

## 1. Introduction

Perinatal depression, occurring during pregnancy or the first year after birth, is a major global public health concern, particularly in low- and middle-income countries (LMICs), where its prevalence has been estimated at 24.7% [1]. As climate change increases the frequency and intensity of extreme heat, understanding how thermal exposures may affect perinatal mental health has become urgent [2]. Heat exposure has been linked to postpartum depression and psychiatric emergency department visits during pregnancy [3,4]. However, this association remains understudied, particularly in low-resource settings, and its mechanisms are unclear [5].

Sleep disruption is a plausible pathway linking heat exposure and perinatal mental health. In a meta-analysis, perinatal women with insomnia symptoms had about 3 to 4 times higher odds of clinically relevant depression and nearly 3 times higher odds of anxiety [6]. A longitudinal study suggested a bidirectional relationship between maternal sleep difficulties and psychological symptoms [7]. A multinational study found that higher ambient temperatures were associated with reduced sleep duration, with greater losses among women and residents of lower-income countries [8]. These findings support a heat-sleep-mental health pathway [9], in which heat disrupts sleep, and poorer sleep is associated with depressive and anxiety symptoms [8–12]. Mediation analysis has been used to test this pathway: among youth presenting to a psychiatric emergency department, insomnia mediated the association between nighttime temperature and suicidality [13].

These relationships may be particularly relevant in sub-Saharan Africa, where high temperatures meet limited access to cooling technologies and inadequate housing. Qualitative research has documented how heat affects fatigue, sleep quality, and well-being during pregnancy in this region [14,15]. Quantitatively, greater heat stress during pregnancy was associated with higher psychosocial stress in Ghana [16], and in South Africa, higher outdoor temperatures were linked to heat strain symptoms, including sleep disturbance, among pregnant and postpartum women [17]. Where housing offers little thermal comfort, indoor temperatures can remain higher at night [18], and whether women sleep indoors or outdoors may also shape how heat affects sleep, a dimension that has received little attention.

To address these gaps, we conducted an ecological momentary assessment (EMA) study using interviewer-administered daily diaries [19] among pregnant and postpartum women in northern Senegal to distinguish day-to-day changes within each woman from differences between women. Our primary objective was to examine the association of previous-day maximum outdoor temperature with daily depressive and anxiety symptoms. We hypothesized that higher temperatures would be associated with poorer sleep and higher depressive symptom scores, and that sleep quality would mediate part of this association. Secondary objectives were to examine associations of temperature with sleep and whether they differed by sleeping location, associations of sleep with psychological symptoms within and between women, and indirect associations of temperature with symptoms through sleep.

## 2. Material and methods

### 2.1. Study design, setting, and participants

This cohort study used EMA and followed the STROBE reporting guideline [20]. It was nested in SPRINT-Sen, a population health intervention research project on extreme heat and maternal health in northern Senegal [21]. The Matam region, in northeastern Senegal along the Senegal River, has a hot semi-arid climate, with maximum temperatures often above 40 °C from April to July. Each of the 4 study sites (Soubalo, Ourossogui, Taïba, Gaol) has a health post with a SPRINT-Sen weather station. Pregnant women and mothers of infants younger than 12 months, aged 15 years or older, were randomly selected from the SPRINT-Sen household sampling frame, an exhaustive census of households in the 4 sites that included a pregnant woman or a breastfeeding mother. Sample size was determined by the feasibility of daily home visits and was within the range of perinatal EMA studies [22,23]. Follow-up took place from June 9 to July 1, 2026, at the end of the hot season. The study was approved by the National Ethics Committee for Health Research of Senegal (No. 0000158/MSAS/CNERS/SP, June 25, 2024), and all participants provided oral and written informed consent. Parental permission was also required for participants younger than 18 years (n = 4).

### 2.2. Data collection and measures

Trained community workers administered a brief questionnaire, translated into Pulaar and Wolof, which was pretested before data collection (Supplementary Methods). Data were collected during daily home visits for up to 21 days.

The outcomes were depressive symptoms (2 items adapted from the PHQ-2 [24]; range, 0-6), anxiety (2 items adapted from the GAD-2 [25]; range, 0-8), poor mood (0-4), and irritability (0-4). For the preceding night, women reported sleep quality (0-4), lack of rest (0-4), number of awakenings (0-10), and sleeping location (indoors only, outdoors only, or both). Sleep measures covered domains included in the Consensus Sleep Diary [26] and were analyzed separately. Mood, irritability, and sleeping location items were developed for this study. Higher scores indicate greater difficulties. The adapted daily symptom scores have no validated diagnostic cutoff, so we did not estimate prevalence. Item wording and exploratory thresholds are given in the Supplementary Methods.

The exposure was the previous-day maximum outdoor temperature (Tmax), defined as the highest of the hourly readings recorded by the SPRINT-Sen weather station at each site [27].

### 2.3. Statistical analysis

Associations of Tmax with each outcome were estimated with linear mixed models including random intercepts for woman and site-date, adjusted for site and pregnancy or postpartum status. Models included each woman’s mean Tmax and the daily deviation from the mean for their observation period, and estimates are reported per 5 °C to facilitate interpretation and comparison with previous studies [13], a contrast within the observed range (34.7 °C to 42.6 °C). To account for higher scores at the start of follow-up, the primary model included separate indicators for assessments 1 to 3 and a linear term for assessment rank. The sensitivity model treated assessment rank as categorical. A Tmax by sleeping-location interaction compared slopes between indoor-only and outdoor-only assessments; nights spent in both locations (248 assessments), mostly rainy nights, were excluded from these comparisons.

Associations of sleep with psychological symptoms were estimated with the same covariates and random intercepts, without temperature, separating within-woman from between-woman components. Because outcomes were ordinal scores, ordinal estimating equations were used as a sensitivity analysis.

To test the hypothesis that sleep mediates part of the association between Tmax and depressive symptoms, we estimated indirect associations through sleep quality and lack of rest. Each indirect association was estimated as the product of the temperature–sleep and sleep–depressive symptom coefficients. We calculated percentile 95% CIs from 2000 bootstrap replicates, resampling both participants and site-dates in each replicate. We also compared within-person slopes of sleep quality on depressive symptoms between indoor-only and outdoor-only assessments. Because the study was not designed for mediation analysis and sleep and symptoms were reported together, these analyses were considered exploratory. To account for multiple comparisons, we applied Holm correction [28]. Within each assessment-rank specification, we adjusted separately for the 7 temperature–outcome associations and the 7 temperature-by-sleeping-location interactions. For the 12 pairs of sleep measures and psychological symptom scores, we adjusted the within-person and between-person tests separately. Analyses were conducted in R version 4.6.1 using the lme4 package for the linear mixed models [29].

## 3. Results

### 3.1. Participants and daily assessments

All 223 eligible women approached agreed to participate. They contributed 4681 assessments across 4 sites in northern Senegal; 68 (30.5%) were pregnant and 155 (69.5%) were mothers of infants younger than 12 months (Table 1). Mean (SD) maternal age was 29.3 (6.9) years among 205 women with available data, and median (IQR) infant age was 7.1 (3.1-9.4) months among 138 mothers. Mean (SD) scores were 1.32 (1.46) for anxiety, 2.54 (1.35) for depressive symptoms, 1.83 (0.79) for poor sleep quality, and 2.37 (1.03) for lack of rest, with 1.37 (1.03) awakenings per night (Supplementary Table S1). On average, women had scores at or above the exploratory threshold (≥3) for depressive symptoms on 55.5% of their assessments (95% CI, 51.1%-59.9%), anxiety on 19.1% (95% CI, 16.5%-21.8%), and poor sleep quality on 14.5% (95% CI, 12.9%-16.1%) (Supplementary Table S2). These exploratory thresholds are not validated for daily assessments; the proportions describe the frequency of elevated scores, not the prevalence of clinical disorders.

**Table 1.** Characteristics of the Participants.

| **Characteristic** | **Overall**<br>**(N = 223)** | **Pregnant women**<br>**(n = 68)** | **Mothers of an infant aged <12 mo**<br>**(n = 155)** |
|---|---|---|---|
| Maternal age, mean (SD), year | 29.3 (6.9) | 29.3 (7.0) | 29.3 (6.9) |
| Maternal age unavailable, No. (%) | 18 (8.1) | 7 (10.3) | 11 (7.1) |
| **Study site, No. (%)** |  |  |  |
| Soubalo | 63 (28.3) | 18 (26.5) | 45 (29.0) |
| Taïba | 63 (28.3) | 16 (23.5) | 47 (30.3) |
| Ourossogui | 59 (26.5) | 25 (36.8) | 34 (21.9) |
| Gaol | 38 (17.0) | 9 (13.2) | 29 (18.7) |
| Infant age, median (IQR), months | NA | NA | 7.1 (3.1-9.4) |
| **Infant age, No. (%)** |  |  |  |
| 0 to <3 mo | NA | NA | 34 (21.9) |
| 3 to <6 mo | NA | NA | 23 (14.8) |
| 6 to <9 mo | NA | NA | 41 (26.5) |
| 9 to <12 mo | NA | NA | 40 (25.8) |
| Infant age unavailable | NA | NA | 17 (11.0) |

Abbreviations: IQR, interquartile range; NA, not applicable; SD, standard deviation.
Percentages use the column total; available observations are used for age summaries. Maternal age was available for 205 women (61 pregnant women and 144 mothers). Infant age applies only to mothers and was available for 138 of 155. Daily assessments, sleeping location, and repeated score distributions are reported separately in Supplementary Table S1.

### 3.2. Temperature and daily symptoms

Previous-day Tmax ranged from 34.7 °C to 42.6 °C (Supplementary Table S3), and 4533 assessments across 88 site-dates (21 to 23 calendar dates per site) were eligible for temperature analyses (Supplementary Table S4). In the primary model, each 5 °C increase in previous-day Tmax was associated with 0.25 additional depressive symptom points (95% CI, 0.09-0.41; *P* = .003; Holm-adjusted *P* = .01), about one-quarter of the typical day-to-day within-person variation seen in our sample (median within-woman SD, 0.90 points) (Table 2). A 5 °C increase was also associated with poorer sleep quality (0.35 points; 95% CI, 0.21-0.50), greater lack of rest (0.24 points; 95% CI, 0.10-0.37), more awakenings (0.16; 95% CI, 0.04-0.28), and poorer mood (0.15 points; 95% CI, 0.07-0.24), but not with anxiety or irritability. In the sensitivity model, estimates were smaller and less precise, particularly for lack of rest, and none remained significant after Holm correction; estimates were 0.22 points for sleep quality (95% CI, 0.05-0.39) and 0.17 points for depressive symptoms (95% CI, −0.03 to 0.37).

**Table 2.** Within-Person Associations of Previous-Day Maximum Outdoor Temperature With Daily Outcomes.

| **Outcome** | **No. of<br>assessments** | **Primary model<br>(early-assessment indicators + linear trend)<sup>a</sup><br>β per 5 °C (95% CI)** | **P value** | **Holm-adjusted P value<sup>c</sup>** | **Sensitivity model (categorical assessment rank)<sup>b</sup><br>β per 5 °C (95% CI)** | **P value** | **Holm-adjusted P value<sup>c</sup>** |
|---|---|---|---|---|---|---|---|
| Poor sleep quality (0-4) | 4520 | **0.35 (0.21 to 0.50)** | <.001 | <.001 | 0.22 (0.05 to 0.39) | .01 | .08 |
| Depressive symptoms (0-6) | 4488 | **0.25 (0.09 to 0.41)** | .003 | .01 | 0.17 (−0.03 to 0.37) | .09 | .47 |
| Lack of rest (0-4) | 4516 | **0.24 (0.10 to 0.37)** | <.001 | .003 | 0.05 (−0.12 to 0.21) | .56 | >.99 |
| Nocturnal awakenings, No. | 4412 | **0.16 (0.04 to 0.28)** | .01 | .035 | 0.09 (−0.07 to 0.24) | .27 | >.99 |
| Poor mood (0-4) | 4512 | **0.15 (0.07 to 0.24)** | <.001 | .003 | 0.14 (0.03 to 0.25) | .015 | .09 |
| Irritability (0-4) | 4511 | 0.04 (−0.07 to 0.15) | .45 | .89 | 0.00 (−0.15 to 0.14) | .97 | >.99 |
| Anxiety (0-8) | 4513 | 0.02 (−0.17 to 0.21) | .85 | .89 | −0.01 (−0.26 to 0.24) | .96 | >.99 |

Abbreviations: β, regression coefficient; CI, confidence interval; Tmax, maximum outdoor temperature.
<sup>a</sup> Linear mixed models with random intercepts for woman and site-date, adjusted for site, pregnancy or postpartum status, and woman-level mean Tmax. Time was modeled with indicators for assessment 1 to 3, allowing early responses to differ from later ones, and a linear trend in assessment rank. β is the within-person difference in score points, or in number of awakenings for nocturnal awakenings, per 5 °C higher previous-day Tmax relative to the woman’s mean. The analysis included 223 women (68 pregnant women and 155 mothers) and 88 site-dates.
<sup>b</sup> Linear mixed models with assessment rank, the order of completed assessments, modeled as a categorical variable.
<sup>c</sup> Holm correction across the 7 outcomes, applied separately within each model. Bold indicates Holm-adjusted *P* < .05.

### 3.3. Reported sleeping location

Because temperature was most clearly associated with sleep, we examined whether this association differed by where women slept. Among 4612 assessments with a reported sleeping location, 3384 (73.4%) were outdoors only, 980 (21.2%) indoors only, and 248 (5.4%) both. The association of Tmax with poor sleep was stronger on indoor-only nights (Figure 1). Per 5 °C, the difference in slopes (indoor minus outdoor nights) was 0.23 points for poor sleep quality (95% CI, 0.09-0.37; Holm-adjusted *P* = .01) and 0.35 points for lack of rest (95% CI, 0.16-0.54; Holm-adjusted *P* = .002) in the primary model, with similar differences in the sensitivity model (Figure 1).

**Figure 1.**
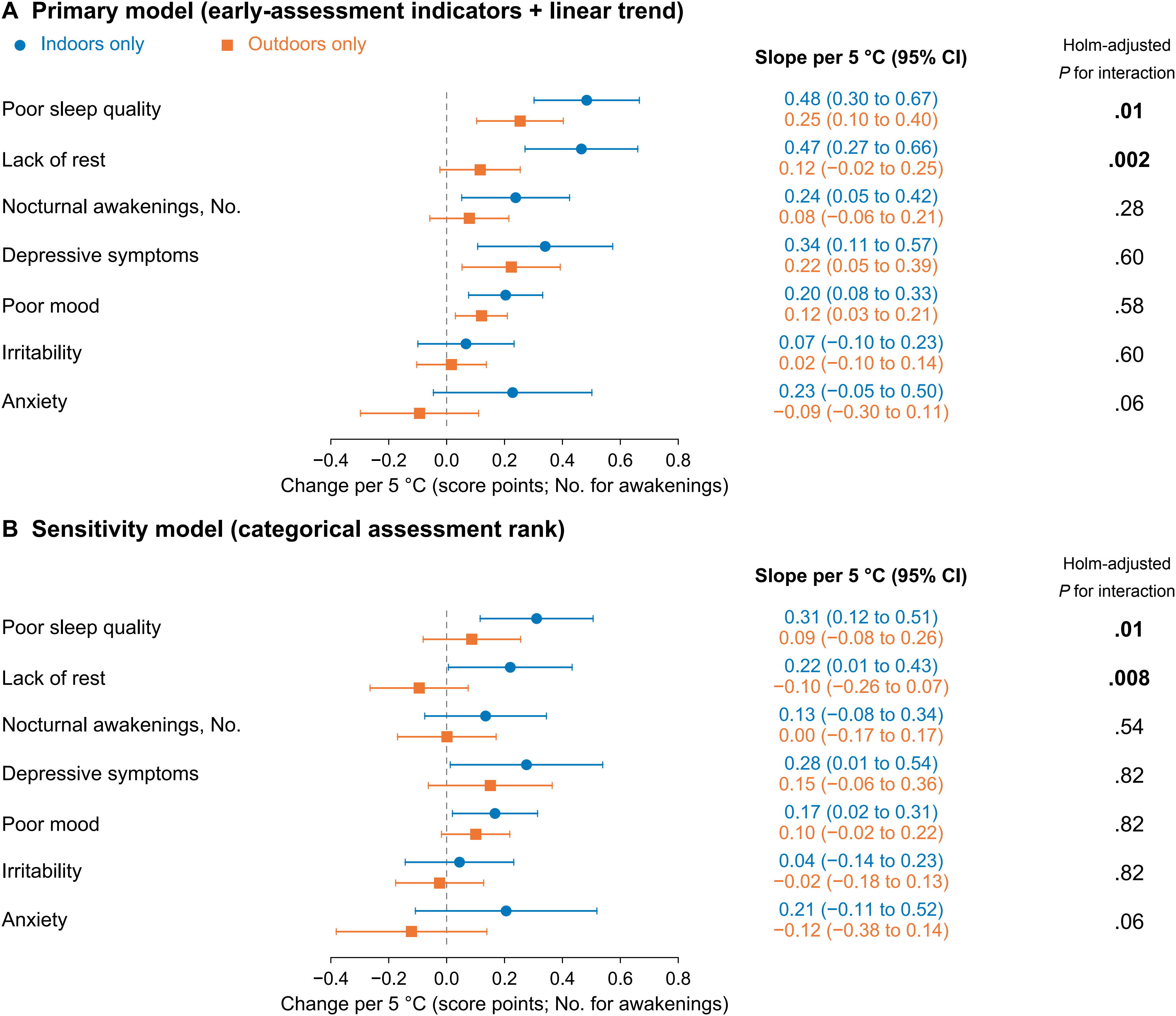
Associations of Previous-Day Maximum Outdoor Temperature With Daily Outcomes by Sleeping Location. Slopes per 5 °C higher previous-day maximum outdoor temperature (Tmax) for indoor-only assessments (blue circles) and outdoor-only assessments (orange squares), with nominal 95% CIs. Panel A shows the primary model, with indicators for assessments 1–3 and a linear trend in assessment rank; panel B shows the sensitivity model, with categorical assessment rank. Estimates represent changes in score points, except for nocturnal awakenings, which are expressed as changes in number. Models included random intercepts for woman and site-date and adjustment for site and pregnancy or postpartum status. Assessments reporting both sleeping locations were excluded. The right-hand column reports Holm-adjusted P values for the Tmax-by-location interaction, corrected across 7 outcomes separately within each model; bold indicates adjusted P <.05. Analyses included 223 women; outcome-specific assessment counts are provided in Supplementary Table S4. Associations are observational.

### 3.4. Sleep and psychological symptoms

We then examined how sleep itself was associated with psychological symptoms (Table 3). Within women, poorer-than-usual sleep quality, greater lack of rest, and more nocturnal awakenings were associated with higher depressive symptom, poor mood, irritability, and anxiety scores; all 12 associations remained significant after Holm correction. A 1-point worse-than-mean sleep quality score was associated with 0.40 additional depressive symptom points (95% CI, 0.36-0.45) and 0.26 additional anxiety points (95% CI, 0.21-0.31). Between women, each 1-point worse mean sleep quality score was associated with 1.33 additional depressive symptom points (95% CI, 1.08-1.58) and 1.13 additional anxiety points (95% CI, 0.87-1.40). Mean sleep quality and lack of rest were associated with all 4 psychological outcomes, whereas the average number of awakenings was associated with none after Holm correction. The ordinal sensitivity analysis yielded the same pattern of associations (Supplementary Table S5).

**Table 3.** Within-Person and Between-Person Associations of Sleep With Daily Psychological Symptoms.

| **Outcome and sleep measure** | **No. of assessments** | **Within-person<sup>a</sup><br>β (95% CI)** | **P<br>value** | **Holm-adjusted<br>P value<sup>c</sup>** | **Between-person<sup>b</sup><br>β (95% CI)** | **P<br>value** | **Holm-adjusted<br>P value<sup>c</sup>** |
|---|---|---|---|---|---|---|---|
| **Depressive symptoms** |  |  |  |  |  |  |  |
| Poor sleep quality (0-4) | 4481 | **0.40 (0.36 to 0.45)** | <.001 | <.001 | **1.33 (1.08 to 1.58)** | <.001 | <.001 |
| Lack of rest (0-4) | 4477 | **0.32 (0.29 to 0.36)** | <.001 | <.001 | **1.11 (0.95 to 1.27)** | <.001 | <.001 |
| Nocturnal awakenings, No. | 4374 | **0.12 (0.08 to 0.16)** | <.001 | <.001 | 0.05 (−0.13 to 0.23) | .58 | .58 |
| **Poor mood** |  |  |  |  |  |  |  |
| Poor sleep quality (0-4) | 4505 | **0.31 (0.29 to 0.34)** | <.001 | <.001 | **0.77 (0.70 to 0.85)** | <.001 | <.001 |
| Lack of rest (0-4) | 4501 | **0.24 (0.22 to 0.26)** | <.001 | <.001 | **0.48 (0.42 to 0.55)** | <.001 | <.001 |
| Nocturnal awakenings, No. | 4397 | **0.10 (0.08 to 0.13)** | <.001 | <.001 | 0.07 (−0.001 to 0.15) | .052 | .21 |
| **Irritability** |  |  |  |  |  |  |  |
| Poor sleep quality (0-4) | 4505 | **0.14 (0.11 to 0.17)** | <.001 | <.001 | **0.59 (0.46 to 0.71)** | <.001 | <.001 |
| Lack of rest (0-4) | 4500 | **0.12 (0.10 to 0.15)** | <.001 | <.001 | **0.33 (0.23 to 0.43)** | <.001 | <.001 |
| Nocturnal awakenings, No. | 4396 | **0.06 (0.03 to 0.08)** | <.001 | <.001 | 0.05 (−0.04 to 0.13) | .29 | .58 |
| **Anxiety** |  |  |  |  |  |  |  |
| Poor sleep quality (0-4) | 4506 | **0.26 (0.21 to 0.31)** | <.001 | <.001 | **1.13 (0.87 to 1.40)** | <.001 | <.001 |
| Lack of rest (0-4) | 4501 | **0.21 (0.17 to 0.25)** | <.001 | <.001 | **0.70 (0.50 to 0.90)** | <.001 | <.001 |
| Nocturnal awakenings, No. | 4399 | **0.14 (0.10 to 0.19)** | <.001 | <.001 | 0.12 (−0.06 to 0.30) | .18 | .53 |

Abbreviations: β, regression coefficient; CI, confidence interval.
<sup>a</sup> Difference in outcome score points per 1-point worse-than-mean sleep score (relative to each woman’s own mean) or per additional awakening. Separate linear mixed models included within-person and between-person sleep components, site, pregnancy or postpartum status, early-assessment indicators, a linear trend in assessment rank, and random intercepts for woman and site-date, without temperature or sleeping location. Models included 223 women (68 pregnant women and 155 mothers) and 88 site-dates analyzed in Table 2.
<sup>b</sup> Difference in outcome score points between women whose mean sleep scores differ by 1 point (or 1 awakening), from the same models.
<sup>c</sup> Holm correction across 12 tests (4 psychological outcomes × 3 sleep measures), applied separately to within-person and between-person associations. Bold indicates Holm-adjusted *P* < .05.

In an exploratory analysis, worse-than-mean sleep quality was associated with higher depressive symptom scores both indoors (0.32 points; 95% CI, 0.12-0.54) and outdoors (0.44 points; 95% CI, 0.33-0.58), with no statistically significant difference between locations (−0.12 points; 95% CI, −0.38 to 0.13) (Supplementary Table S6).

### 3.5. Exploratory mediation analysis

We fitted separate exploratory mediation models for sleep quality and lack of rest (Figure 2). In the primary model, the total association estimated without including sleep was 0.25 depressive symptom points per 5 °C (95% CI, 0.05-0.48). The indirect association was 0.14 points (95% CI, 0.07-0.24) through poor sleep quality and 0.08 points (95% CI, 0.02-0.15) through lack of rest. Both direct associations, estimated after including the respective sleep measure, had CIs including zero. In the sensitivity model, indirect associations were smaller and their CIs included zero (poor sleep quality, 0.09 points; 95% CI, −0.02 to 0.22; lack of rest, 0.02 points; 95% CI, −0.06 to 0.13).

**Figure 2.**
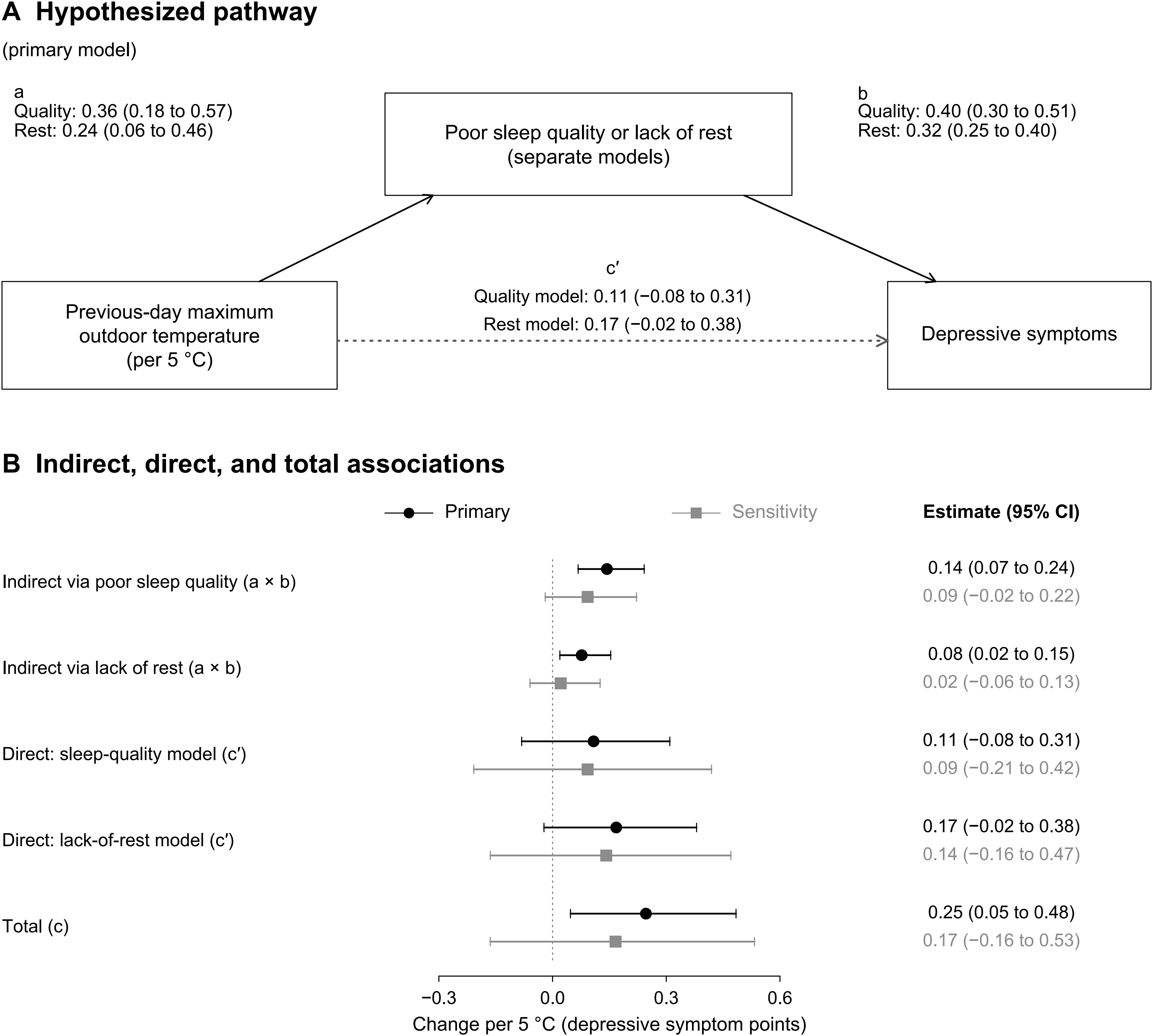
Exploratory Mediation Analysis of Previous-Day Maximum Outdoor Temperature, Sleep, and Depressive Symptoms. A, Hypothesized pathway, with estimates from the primary model. Sleep quality and lack of rest were examined in separate models. Path a represents the temperature–sleep association, in sleep score points per 5 °C; path b represents the within-person sleep–depressive symptom association, adjusted for temperature, in depressive symptom points per sleep score point. Path c′ represents the temperature–depressive symptom association after inclusion of the respective sleep measure. Solid arrows indicate 95% CIs excluding zero; dotted arrows indicate CIs including zero. B, Indirect (a × b), direct (c′), and total (c) associations, expressed in depressive symptom points per 5 °C, for the primary model (early-assessment indicators plus a linear trend; black circles) and sensitivity model (categorical assessment rank; gray squares). Models included within-person and between-person components, adjustment for site and pregnancy or postpartum status, and random intercepts for woman and site-date. Analyses used a common sample of 4471 assessments from 223 women across 88 site-dates. Percentile 95% CIs were obtained from 2000 bootstrap replicates resampling participants and site-dates and were not adjusted for multiple comparisons. The common sample and bootstrap estimation account for differences from Table 2. These exploratory indirect associations do not establish causal mediation.

## 4. Discussion

In this study of 223 pregnant and postpartum women followed daily during the hot season in northern Senegal, hotter days were followed by higher next-day depressive symptom scores, but this association was modest and did not persist in the sensitivity model, and we found none with anxiety. Hotter days were also followed by poorer sleep, especially among women who slept indoors, and poorer sleep was associated with worse psychological symptoms. Part of the association between heat and depressive symptoms appeared to pass through poorer sleep in the primary model, but not in the sensitivity model. Sleep, and the conditions in which women sleep, may therefore be one pathway linking heat and maternal mental health. Few studies have examined this pathway with daily data in sub-Saharan Africa. In Ghana, heat stress during pregnancy was associated with psychosocial stress, and in South Africa, heat was linked to sleep disturbance among pregnant and postpartum women [16,17].

Differences in exposures and outcomes preclude direct comparison. Our study followed women through 3 weeks of ordinary hot-season conditions rather than a single heat wave, and daily home visits allowed women with limited literacy or no smartphone, often excluded from EMA and mental health studies, to take part. Because follow-up began late in the hot season, after about 2 months of hot-season exposure, women were likely already acclimatized; the decline in scores over the first assessments more plausibly reflects habituation to the questionnaire, a Hawthorne effect, or an unintended therapeutic effect of daily visits [30].

Acclimatization may also explain why the association with depressive symptoms was modest. Because follow-up took place entirely within the hot season, day-to-day contrasts were between hot and very hot days. It also began after the May peak, when temperatures of 43 °C to 45 °C were forecast in the region [31]. Acclimatization and coping practices, such as moving to the courtyard to sleep, where it can be cooler than inside at night, may dampen the effect of day-to-day changes. Adaptation also has limits, and associations could become stronger as temperatures exceed what people can tolerate physiologically [32]. For an individual woman on a given day, a 0.25-point increase on a 0 to 6 scale is small. Yet when symptom levels are already high, as here, such small shifts may push some women past a tipping point, a hypothesis that remains to be confirmed, including through qualitative research.

The association between sleep and psychological symptoms was the most consistent result, in line with longitudinal findings on perinatal sleep and depressive symptoms in South Africa [33]. A night rated 1 point worse than the woman’s own mean sleep quality score was associated with 0.40 more depressive symptom points, nearly half of the typical day-to-day variation within a woman. Differences between women were about 3 times larger than changes within women. This gap may reflect persistent differences between women, including underlying depression severity; structural inequalities in housing, resources, and caregiving; or reporting style.

Sleeping location appeared to modify the association between heat and sleep. The association between heat and poor sleep was stronger on nights spent indoors, under both time specifications. Once sleep was poor, however, its association with depressive symptoms was similar indoors and outdoors (Supplementary Table S6), so location seems to matter mainly through sleep itself. Where a woman sleeps also depends on available space, household norms, personal habits, infant care needs, and concerns about safety [34]. Rather than suggesting that women sleep outdoors, these findings call for measuring the temperatures women are exposed to, especially at night, and for understanding why they sleep where they do, to inform interventions that support them.

The indirect associations point to a pathway that needs confirmation. They did not persist in the sensitivity model, and because sleep and symptoms were reported at the same assessment, we cannot tell which came first; mediation estimates from such data may be biased [35]. Studies measuring sleep before symptoms, with nighttime temperature recorded where women sleep, would help clarify this.

### 4.1. Implications for research and maternal health

These findings suggest that sleep could be a practical entry point for protecting maternal mental health during hot periods. Perinatal sleep can be improved: in a randomized trial in the United States of America, cognitive behavioral therapy for insomnia slightly reduced depressive symptoms [36]. In hot, low-resource settings, in-person sleep support would need to be combined with feasible ways to keep nights cooler, such as better ventilation, housing that retains less heat, or more comfortable courtyard sleeping spaces designed with women and local health workers. Following the same women across hot and cooler seasons would provide the thermal contrast this study lacked.

Given how rapidly extreme heat is increasing globally, action need not wait for these studies. Health systems should address mental health risks among pregnant and postpartum women more systematically, particularly during the hot season. This means training health professionals on sleep and mental health, using simple sleep questions to identify women who may be struggling, and dedicating specific funding so frontline workers are not given additional, unsupported tasks. National heat-health plans should also include maternal mental health.

### 4.2. Limitations

First, temperature was measured outdoors, and all women at a site were assigned the same value on a given day, so it may not reflect the indoor or nighttime heat they experienced; indoor temperatures recorded in a subsample of SPRINT-Sen households could not yet be linked to EMA participants. Temperature and calendar time were also closely linked, which likely explains why temperature estimates were weaker in the sensitivity model. Second, a single daily interview rather than self-reports several times a day may have introduced interviewer and social desirability effects and could not capture within-day variation. Third, the PHQ-2 and GAD-2 were designed for a 2-week recall period; their daily adaptations have not been validated, and daily scores are not diagnostic measures, although ordinal models gave consistent results for sleep-symptom associations (Supplementary Table S5). Fourth, women reported sleep and mental health symptoms at the same assessment, and between-woman associations were not adjusted for socioeconomic status or housing, which were available in SPRINT-Sen but not linked to our EMA analyses; this does not affect our main within-woman estimates. Fifth, sleeping location was self-reported and its duration was unknown. Sixth, reported bedtimes and wake times were often inconsistent, so sleep duration could not be analyzed. Finally, results may not apply to the hottest weeks of the year or to less heat-adapted populations.

## 5. Conclusions

Among pregnant and postpartum women living with sustained high temperatures in Senegal, hotter days were followed by poorer sleep and, more modestly, by higher depressive symptoms, and sleep emerged as a plausible pathway between heat and maternal mental health. Sleep and nighttime thermal conditions are promising targets for studies aiming to protect maternal mental health as heat becomes more frequent and intense.

## Supporting information

strobe

suuplem

## Data availability

Deidentified data are stored on encrypted Huma-Num and institutional servers, in line with the FAIR principles, and are available from the corresponding author on reasonable request.

## Declaration of generative AI and AI-assisted technologies in the manuscript preparation process

During the preparation of this work, the authors used ChatGPT (GPT-6.1, OpenAI) and Claude (Opus 5.5, Anthropic) from August to December 2026 for translation, readability of the translated text, reference formatting, and troubleshooting of code. After using these tools, the authors reviewed and edited the content as needed and take full responsibility for the content of the published article.

## Acknowledgements

We thank the participants and community workers who made the daily assessments possible.

## CRediT authorship contribution statement

**Jean-Marc Goudet:** Conceptualization, Investigation, Formal analysis, Writing – original draft, Writing – review and editing. **Mouhammad Zaidou:** Conceptualization, Investigation, Formal analysis, Writing – review and editing. **Andrainolo Ravalihasy:** Formal analysis, Writing – review and editing. **Rémi Lefèvre:** Formal analysis, Writing – review and editing. **Fatimata Sow:** Writing – review and editing. **Jihye Park:** Writing – review and editing. **Emmanuel Bonnet:** Investigation, Resources, Writing – review and editing. **Adama Faye:** Conceptualization, Investigation, Supervision, Writing – review and editing. **Joshua Wortzel:** Conceptualization, Formal analysis, Supervision, Writing – review and editing. **Valéry Ridde:** Conceptualization, Investigation, Supervision, Funding acquisition, Writing – review and editing.

