## Supplementary material for "Heat, Sleep, and Depressive Symptoms Among Pregnant and Postpartum Women in Northern Senegal": strobe

### STROBE checklist for cohort studies

#### Title, Abstract, Introduction, and Methods

| Item | Topic | Location | Reporting in this study |
|---|---|---|---|
| 1a | Study design | Abstract; 2.1 Study design, setting, and participants | Cohort study with interviewer-administered daily EMA. |
| 1b | Balanced abstract | Abstract | Primary estimates, the sensitivity model, and indirect associations are reported; causal mediation is not claimed |
| 2 | Rationale | 1 Introduction | Perinatal depression, heat, sleep, and the lack of daily data from low-resource settings. |
| 3 | Objectives and hypotheses | 1 Introduction | Primary and secondary objectives and the hypothesized sleep pathway are stated; mediation and location-specific sleep-symptom analyses are exploratory |
| 4 | Design features | 2.1 Study design, setting, and participants | Repeated daily assessments for up to 21 completed visits per woman |
| 5 | Setting and dates | 2.1 Study design, setting, and participants; Table S3 | Four sites in northern Senegal; assessments June 9–July 1, 2026; preceding-day temperature dates June 8–30. |
| 6a | Eligibility selection and follow-up | 2.1 Study design, setting, and participants; 3.1 Participants and daily assessments | Pregnant women and mothers of infants younger than 12 months, aged 15 years or older, randomly selected from an exhaustive household census; 4 participants younger than 18 years, with parental permission; all 223 women approached agreed to participate. |
| 6b | Matching | Not applicable | No matched cohort design was used. |
| 7 | Variable definitions | 2.2 Data collection and measures and 2.3 Statistical analysis; Supplementary Methods | Outcomes (depressive symptoms, anxiety, poor mood, irritability), sleep measures (sleep quality, lack of rest, awakenings), sleeping location, exposure (previous-day Tmax), covariates (site, pregnancy or postpartum status, assessment time), and within-woman and between-woman components are defined. |

### Measurement, Bias, and Statistical Methods

| Item | Topic | Location | Reporting in this study |
| --- | --- | --- | --- |
| 8 | Data sources and measurement | 2.2 Data collection and measures; Supplementary Methods | Questionnaire translated into Pulaar and Wolof and pretested; item wording, recall periods, and response scales in Supplementary Methods. Tmax was the highest hourly reading from the SPRINT-Sen weather station at each site. |
| 9 | Bias | 2.3 Statistical analysis; 4.2 Limitations; Tables S4 and S5 | Adjustment for early-assessment elevation, sensitivity model for time, and discussion of measurement, reporting, and temporal-ordering biases. |
| 10 | Study size | 2.1 Study design, setting, and participants | Determined by the feasibility of daily home visits and within the range of perinatal EMA studies; no formal sample size calculation. |
| 11 | Quantitative variables | 2.2 Data collection and measures and 2.3 Statistical analysis; Table S2 | Scores analyzed as continuous; Tmax reported per 5 °C and split into each woman’s mean and daily deviation; exploratory thresholds defined and described as nonclinical. |
| 12a | Statistical methods | 2.3 Statistical analysis; Tables 2 and 3 | Linear mixed models with random intercepts for woman and site-date, adjusted for site, pregnancy or postpartum status, and assessment time; within-woman and between-woman components; Holm correction within prespecified families; R version 4.6.1 with lme4. |
| 12b | Subgroups and interactions | 2.3 Statistical analysis; 3.3 Reported sleeping location; Table S6 | Tmax-by-sleeping-location interaction; location-specific sleep-depressive symptom associations. |
| 12c | Missing data | 2.2 Data collection and measures; Supplementary Methods; Tables S1 and S4 | No imputation; all valid assessments used for each outcome; counts by outcome and model reported. |
| 12d | Incomplete follow-up | 3.1 Participants and daily assessments; Table S1 | No participant was lost to follow-up; 221 women completed 21 assessments and 2 completed 20. |
| 12e | Sensitivity analyses | 2.3 Statistical analysis; 3 Results; Table S5 | Sensitivity model with categorical assessment rank; ordinal estimating equations for sleep-symptom associations; indirect associations under both time specifications. |

#### Participants, Descriptive Data, and Estimates

| Item | Topic | Location | Reporting in this study |
| --- | --- | --- | --- |
| 13a | Numbers at each stage | 3.1 Participants and daily assessments; Tables S1 and S4 | 223 women approached and included; 4681 of 4683 scheduled assessments completed; 4533 eligible for temperature analyses; 4412 to 4520 by outcome; 4471 in mediation models. |
| 13b | Reasons for nonparticipation or exclusion | 3.1 Participants and daily assessments; Table S4 | No refusals. Of 148 assessments excluded from temperature analyses: missing or invalid date (60), unverifiable date (83), duplicate date (4), date outside the temperature data period (1). |
| 13c | Flow diagram | 3.1 Participants and daily assessments; Tables S1 and S4 | Participant and assessment counts are given in the text and supplementary tables; no separate flow diagram. |
| 14a | Participant characteristics | 3.1 Participants and daily assessments; Table 1; Tables S1 and S3 | Maternal age, pregnancy or postpartum status, site, infant age, daily scores, sleeping location, and temperature by site. |
| 14b | Missing data by variable | Table 1; Tables S1 and S4 | Maternal age missing for 18 women and infant age for 17 mothers; missing responses by indicator reported. |
| 14c | Follow-up time | 2 Material and methods and 3 Results; Tables S1 and S3 | Up to 21 daily assessments per woman; 88 site-dates (21 to 23 per site). |
| 15 | Outcome data | 3.1 Participants and daily assessments; Tables S1 and S2 | Mean daily scores and mean woman-level proportions above exploratory thresholds; no clinical prevalence estimated. |
| 16a | Main results | 3 Results; Tables 2 and 3; Tables S5 and S6 | Estimates with 95% CIs, unadjusted and Holm-adjusted P values. Estimates are adjusted only for design variables (site, pregnancy or postpartum status, assessment time); within-woman estimates are not confounded by stable characteristics. |
| 16b | Category boundaries | Table 1; Table S2; 2.3 Statistical analysis | Infant-age groups, exploratory thresholds, time specifications, and sleeping-location categories defined. |
| 16c | Absolute risk | Not applicable | Outcomes are continuous scores. |
| 17 | Additional analyses | 3.3-3.5 Results; Tables S5 and S6; Figure captions (Figures 1 and 2) | Tmax-by-location interactions, ordinal analyses, location-specific sleep-symptom associations, and exploratory mediation by sleep quality and lack of rest. |

#### Discussion and Other Information

| Item | Topic | Location | Reporting in this study |
|---|---|---|---|
| 18 | Key results | 4 Discussion; 5 Conclusions | Summarized in relation to the study objectives, including dependence on the time specification. |
| 19 | Limitations | 4.2 Limitations | Outdoor site-level exposure, link between temperature and calendar time, single daily interview, adapted unvalidated scales, concurrent reporting of sleep and symptoms, unmeasured household characteristics, self-reported sleeping location, and inconsistent reported bedtimes and wake times, which prevented analysis of sleep duration. |
| 20 | Interpretation | 4 Discussion | Interpreted in light of the sensitivity model, multiple comparisons, and previous studies; indirect associations not interpreted as causal mediation. |
| 21 | Generalizability | 4.1 Implications for research and maternal health and 4.2 Limitations | Results may not apply to the hottest weeks of the year or to less heat-adapted populations. |
| 22 | Funding | Funding (title page) | FRM grant ENV202309017200; Inserm Climate Change and Health booster program; ANR grant ANR-24-CE36-1129-01; funders had no role in the study. |
