## Supplementary material for "Heat, Sleep, and Depressive Symptoms Among Pregnant and Postpartum Women in Northern Senegal": suuplem

#### Contents



Supplementary Methods. Daily Questionnaire and Scoring

Table S1. Assessments, Sleeping Location, and Repeated Daily Scores

Table S2. Mean Woman-Level Proportions of Responses at or Above Exploratory Thresholds

Table S3. Previous-Day Maximum Outdoor Temperature by Site

Table S4. Model-Specific Assessment Counts and Sleeping-Location Contributions

Table S5. Ordinal Sensitivity Analysis of Sleep–Symptom Associations

Table S6. Within-Person Association of Poor Sleep Quality With Depressive Symptoms by Reported Sleeping Location



This supplementary material has been provided by the authors to give readers additional information about their work.

#### Supplementary Methods. Daily Questionnaire and Scoring

Items below are English translations from the original questionnaire in French, which was translated into Pulaar and Wolof and pretested before data collection. Interviews were administered orally. For all scored indicators, higher values indicate more difficulty.

| Daily measure | Prompt or content | Scoring |
| --- | --- | --- |
| Anxiety | Feeling nervous, anxious, or tense; difficulty controlling or stopping worries over the past 24 hours. | Two items, each scored from 0 (not at all), 1 (a little), 2 (moderately), 3 (a lot), 4 (extremely), were summed (range, 0-8). Both responses were required. |
| Depressive symptoms | Interest or pleasure in activities; feeling sad, depressed, or hopeless over the past 24 hours. | The interest or pleasure item was scored 0 (much interest or pleasure throughout the day), 1 (interest or pleasure in several activities), 2 (little interest or pleasure), or 3 (no interest or pleasure). The sadness or hopelessness item was scored 0 (at no time during the day), 1 (sometimes), 2 (often), or 3 (almost all day). Both responses were required and summed (range, 0-6). |
| Irritability | Feeling angry, irritable, or easily annoyed over the past 24 hours. | 0 (not at all), 1 (a little), 2 (moderately), 3 (a lot), or 4 (extremely). |
| Poor mood | Overall mood today. | 0 (excellent), 1 (good), 2 (average), 3 (poor), or 4 (very poor). |
| Poor sleep quality | Overall sleep quality the preceding night. | 0 (excellent), 1 (good), 2 (average), 3 (poor), or 4 (very poor). |
| Lack of rest | How rested the participant felt on waking. | 0 (extremely rested), 1 (very rested), 2 (moderately rested), 3 (slightly rested), or 4 (not at all rested). |
| Nocturnal awakenings | Number of times the participant woke the preceding night. | Count (observed range, 0-10). |
| Sleeping location | Where the participant slept the preceding night. | Multiple-choice responses were grouped as indoors only, outdoors only, or both. |
| Bedtime and wake time | Reported times of going to sleep and waking. | Time (hours and minutes). |

The daily adaptations of the PHQ-2 and GAD-2 differ from the source instruments in recall period (daily instead of 2 weeks) and, for the GAD-2, in response scale (0-4 instead of 0-3). Exploratory thresholds and the frequency of elevated responses are given in Table S2. Bedtimes and wake times were often inconsistent and were not analyzed. Missing responses were excluded without imputation.

### Table S1. Assessments, Sleeping Location, and Repeated Daily Scores

| Characteristic or measure | Denominator or valid No. (missing No.) | No. (%) or mean (SD) (95% CI for mean) | Median (IQR) |
| --- | --- | --- | --- |
| **Participants and follow-up** | | | |
| Pregnant women | 223 (0) | 68 (30.5) | NA |
| Mothers of an infant aged <12 mo | 223 (0) | 155 (69.5) | NA |
| Soubalo site | 223 | 63 (28.3) | NA |
| Taïba site | 223 | 63 (28.3) | NA |
| Ourossogui site | 223 | 59 (26.5) | NA |
| Gaol site | 223 | 38 (17.0) | NA |
| Assessments completed | 4683 | 4681 (>99.9) | NA |
| Completed 21 assessments | 223 | 221 (99.1) | NA |
| Completed 20 assessments | 223 | 2 (0.9) | NA |
| **Sleeping location, assessment level** | | | |
| Indoors only | 4612 (69) | 980 (21.2) | NA |
| Outdoors only | 4612 (69) | 3384 (73.4) | NA |
| Both indoors and outdoors | 4612 (69) | 248 (5.4) | NA |
| **Daily scores, assessment level** | | | |
| Anxiety (0-8 scale) | 4606 (75) | 1.32 (1.46) (1.20-1.44) | 1 (0-2) |
| Depressive symptoms (0-6 scale) | 4582 (99) | 2.54 (1.35) (2.42-2.66) | 3 (2-3) |
| Poor sleep quality (0-4 scale) | 4614 (67) | 1.83 (0.79) (1.77-1.88) | 2 (1-2) |
| Lack of rest (0-4 scale) | 4610 (71) | 2.37 (1.03) (2.30-2.44) | 3 (2-3) |
| Nocturnal awakenings (count; 0-10) | 4506 (175) | 1.37 (1.03) (1.28-1.46) | 1 (1-2) |
| Irritability (0-4 scale) | 4605 (76) | 0.69 (0.84) (0.63-0.75) | 0 (0-1) |
| Poor mood (0-4 scale) | 4606 (75) | 1.84 (0.69) (1.79-1.89) | 2 (1-2) |

Abbreviations: IQR, interquartile range; NA, not applicable. Percentages for participants use 223 women; percentages for sleeping location use 4612 assessments with a reported location. Missing responses were excluded from indicator-specific denominators without imputation. 95% CIs for score means account for repeated assessments within women. Anxiety was assessed with 2 adapted items scored 0 to 4 each and depressive symptoms with 2 items scored 0 to 3 each (Supplementary Methods). Higher scores indicate greater difficulty; scores are not clinical diagnoses.

#### Table S2. Mean Woman-Level Proportions of Responses at or Above Exploratory Thresholds

| Indicator | Threshold | Valid assessments per woman, mean (range) | Mean proportion of valid responses, % (95% CI) |
| --- | --- | --- | --- |
| Anxiety | ≥3 (0-8) | 20.7 (10-21) | 19.1 (16.5-21.8) |
| Depressive symptoms | ≥3 (0-6) | 20.5 (10-21) | 55.5 (51.1-59.9) |
| Poor sleep quality | ≥3 (0-4) | 20.7 (10-21) | 14.5 (12.9-16.1) |
| Lack of rest | ≥3 (0-4) | 20.7 (10-21) | 50.3 (47.0-53.6) |
| Nocturnal awakenings | ≥1 | 20.2 (3-21) | 82.1 (79.1-85.0) |
| Irritability | ≥3 (0-4) | 20.7 (10-21) | 4.1 (3.2-5.1) |
| Poor mood | ≥3 (0-4) | 20.7 (10-21) | 11.5 (9.9-13.2) |

Each woman’s proportion is her number of responses at or above the threshold divided by her valid responses for that indicator; the mean gives equal weight to each of the 223 women. Missing responses were excluded without imputation. For nocturnal awakenings, any awakening (≥1) was used because the median was 1 awakening per night (Table S1); this proportion therefore reflects how often nights were interrupted, not severe sleep disturbance. 95% CIs are percentile intervals from 10 000 bootstrap resamples of women, stratified by site. Thresholds are exploratory and are not clinical diagnostic criteria.

#### Table S3. Previous-Day Maximum Outdoor Temperature by Site

| Site | Site-dates, No. | Tmax, mean (SD), °C | Tmax range, °C |
|---|---|---|---|
| Gaol | 21 | 39.0 (1.6) | 34.9-41.2 |
| Ourossogui | 23 | 39.3 (1.8) | 34.9-42.6 |
| Soubalo | 22 | 39.4 (1.5) | 35.6-41.5 |
| Taïba | 22 | 39.6 (1.8) | 34.7-42.6 |

Abbreviation: Tmax, maximum outdoor temperature.

Summaries are based on 88 site-dates (unique combinations of site and assessment date), each counted once regardless of the number of women assessed. Tmax was recorded at each site on the day before assessment. Assessments took place from June 9 to July 1, 2026 (temperatures from June 8 to June 30).

#### Table S4. Model-Specific Assessment Counts and Sleeping-Location Contributions

| Outcome | All valid assessments<br>(No. of assessments) | Temperature model<br>(No. of assessments) | Location interaction model<br>(No. of assessments) | Outdoors only<br>(No. of assessments) | Indoors only<br>(No. of assessments) | Women contributing both locations, No. |
| --- | --- | --- | --- | --- | --- | --- |
| Anxiety | 4606 | 4513 | 4261 | 3298 | 963 | 178 |
| Depressive symptoms | 4582 | 4488 | 4237 | 3279 | 958 | 178 |
| Poor sleep quality | 4614 | 4520 | 4268 | 3301 | 967 | 178 |
| Lack of rest | 4610 | 4516 | 4265 | 3301 | 964 | 178 |
| Nocturnal awakenings | 4506 | 4412 | 4165 | 3247 | 918 | 177 |
| Irritability | 4605 | 4511 | 4258 | 3296 | 962 | 178 |
| Poor mood | 4606 | 4512 | 4259 | 3296 | 963 | 178 |

Of the 4681 recorded assessments, 4533 (96.8%) could be linked to previous-day temperature. The 148 exclusions had a missing or invalid date ($n = 60$), an unverifiable date ($n = 83$), a duplicate date for the same woman ($n = 4$), or a date outside the temperature data period ($n = 1$). All models included 223 women across 88 site-dates. Counts vary by outcome because only assessments with a valid response for that outcome were included; for each outcome, the 2 assessment-rank specifications used the same assessments. Sleeping-location models included only indoor-only or outdoor-only nights. The final column counts women who contributed at least 1 indoor-only and 1 outdoor-only assessment.

#### Table S5. Ordinal Sensitivity Analysis of Sleep–Symptom Associations

| Outcome and sleep measure | No. of assessments | Within-person OR (95% CI) | Holm-adjusted P value | Between-person OR (95% CI) | Holm-adjusted P value | Proportional-odds diagnostic P |
|---|---|---|---|---|---|---|
| **Depressive symptoms** | | | | | | |
| Poor sleep quality | 4481 | **1.89 (1.69 to 2.10)** | <.001 | **7.98 (5.03 to 12.66)** | <.001 | <.001 |
| Lack of rest | 4477 | **1.70 (1.55 to 1.87)** | <.001 | **5.91 (3.97 to 8.78)** | <.001 | <.001 |
| Nocturnal awakenings | 4374 | **1.17 (1.10 to 1.25)** | <.001 | 1.08 (0.88 to 1.33) | .51 | .32 |
| **Poor mood** | | | | | | |
| Poor sleep quality | 4505 | **3.13 (2.63 to 3.72)** | <.001 | **16.85 (10.94 to 25.95)** | <.001 | .32 |
| Lack of rest | 4501 | **2.42 (2.08 to 2.83)** | <.001 | **5.62 (3.91 to 8.09)** | <.001 | .06 |
| Nocturnal awakenings | 4397 | **1.38 (1.26 to 1.51)** | <.001 | 1.25 (0.97 to 1.60) | .35 | .30 |
| **Irritability** | | | | | | |
| Poor sleep quality | 4505 | **1.42 (1.26 to 1.60)** | <.001 | **5.18 (3.45 to 7.76)** | <.001 | .11 |
| Lack of rest | 4500 | **1.38 (1.26 to 1.51)** | <.001 | **2.36 (1.73 to 3.22)** | <.001 | .004 |
| Nocturnal awakenings | 4396 | **1.14 (1.05 to 1.24)** | .002 | 1.13 (0.92 to 1.39) | .51 | .01 |
| **Anxiety** | | | | | | |
| Poor sleep quality | 4506 | **1.43 (1.30 to 1.58)** | <.001 | **5.86 (3.87 to 8.87)** | <.001 | .61 |
| Lack of rest | 4501 | **1.36 (1.25 to 1.49)** | <.001 | **2.73 (1.94 to 3.83)** | <.001 | .22 |
| Nocturnal awakenings | 4399 | **1.20 (1.12 to 1.28)** | <.001 | 1.19 (0.93 to 1.50) | .48 | .07 |

Abbreviation: OR, odds ratio. Ordinal models used the same pair-specific observations as Table 3 in the main text (223 women) and included within-person and between-person sleep components, site, pregnancy or postpartum status, early-assessment indicators (assessments 1-3), and a linear trend in assessment rank. Stacked cumulative binary estimating equations used working independence and robust variance clustered by woman; each binary outcome indicates a score above a given threshold. ORs are for a higher symptom category per 1-point worse sleep score or additional awakening. Holm correction was applied separately to the 12 within-person and 12 between-person tests. The proportional-odds diagnostic tests whether the within-person slope differs across cumulative thresholds; these P values are not adjusted for multiple comparisons.

#### Table S6. Within-Person Association of Poor Sleep Quality With Depressive Symptoms by Reported Sleeping Location

| Reported sleeping location | Women, No. | Assessments, No. | Difference in depressive symptom score, points (95% CI) |
| --- | --- | --- | --- |
| Indoors only | 188 | 954 | 0.32 (0.12 to 0.54) |
| Outdoors only | 213 | 3261 | 0.44 (0.33 to 0.58) |
| Difference in slopes (indoors minus outdoors) | NA | NA | −0.12 (−0.38 to 0.13) |

Abbreviation: NA, not applicable.

Values are differences in depressive symptom score per 1-point worse sleep quality relative to the woman’s own mean, from separate linear mixed models for each sleeping location. Models were adjusted for within-person and between-person Tmax, between-person sleep quality, site, pregnancy or postpartum status, indicators for assessments 1-3, and a linear trend in assessment rank, with random intercepts for woman and site-date. Analyses used complete cases; assessments reporting both sleeping locations were excluded, and women could contribute to both groups. 95% CIs are percentile intervals from 500 bootstrap replicates of women and site-dates; the difference was calculated within each replicate.
